# The Engagement Problem: a question of instrument, cohort, or environment?

**DOI:** 10.64898/2026.12.03.26369573

**Authors:** Sofya Svyatskaya, Kareem Abdelkader, Melanie Fu, Jacob Shinchuk, Zacharia Isaac, Danielle Sarno, Daniel S. Barron

## Abstract

Patient attrition and engagement are perennial challenges in digital health. In our work using digital phenotyping platforms (Beiwe and MyDataHelps) to monitor functional status in patients with chronic musculoskeletal pain, low engagement has hindered efforts to integrate these tools into clinical workflows. Previous interventions to increase user activity, including patient-facing data feedback loops, daily reminders, and recipe content, yielded limited and variable improvements in engagement. This report evaluates the effectiveness of a “nudge” notification intervention designed to address this persistent barrier. Grounded in research altruism, the intervention aimed to improve engagement with our digital platform by highlighting the value of participants’ contributions to advancing pain management research. Notifications were delivered on days 3, 7, 11, 14, 18, 21, 25, and 30 of the intervention period. Changes in activity were assessed by the percentage of days with at least one app entry within a rolling 14-day window and the percentage of participants submitting entries before and after each notification. The intervention showed no discernible improvement in engagement. Median engagement declined from 25% (IQR 0–75) on Day 3 to 0% (IQR 0–30.4) on Day 30. Three participants maintained high engagement (≥50%), while nine demonstrated no activity throughout the intervention. An average of 22.0% of participants submitted an entry on notification days, compared with 18–23% during the preceding 2 days and 18–24% during the following 3 days. A sustained increase in activity was observed following only one notification (Day 21). Engagement remains a persistent barrier to the integration of digital health tools. Sustaining engagement may require iterative, data-driven testing supported by the infrastructure and resources characteristic of technology and product development. This begs the question: Is the current academic research environment equipped to develop digital health tools in ways that supports sustained engagement and, ultimately, clinical value?

## Introduction

Digital tools are reshaping how healthcare is delivered[1]. As technology evolves at an unprecedented rate, its integration into healthcare has the potential to improve patient outcomes and reduce treatment cost [2]. Remote patient monitoring with digital tools, allows clinicians to provide timely interventions, manage risk, and improve patient outcomes through tailored treatment [3][4].

Examples of digital tools used in clinical settings are plentiful, including those that support chronic disease management. For patients with heart failure, a smartphone-based platform has been used to remotely monitor and facilitate medication. With patients reporting weight, blood pressure, heart rate, and daily symptoms, cardiologists were able to make informed treatment decisions by assessing trends in the data. Compared to usual care, the digital intervention resulted in more patients reaching their target medication dose at a faster rate and fewer hospitalizations [5]. Digital interventions designed to support diabetes management demonstrated a similar impact. Self-reported data submitted through a mobile app—including blood glucose levels, carbohydrate intake, and exercise—and wearable device data enabled physicians to identify opportunities to improve diabetes management before complications became critical, resulting in improved glycemic control [6].

However, a tool’s intended impact depends on sustained user engagement, and high attrition rates reported across digital interventions (26%–86%) prevent them from reaching their full potential [7][8] [9] [10] [11]. Few studies prioritize sustained engagement as a research objective, limiting our understanding of how digital tools can maintain long-term engagement and scale effectively. [1] This raises the question of whether academic research settings, where many of these tools are piloted, have the resources and infrastructure to overcome this barrier [12].

Our experience in the Pain Intervention and Digital Research (Pain-IDR) program mirrored this trend. We set out to develop and test a digital tool, in the form of a smartphone app, to remotely monitor patients with chronic musculoskeletal pain. However, low engagement became the primary barrier to longitudinally tracking patients’ functional status, limiting the app’s potential to inform clinical decisions. Earlier in the program, only 39 of 77 enrolled participants (49%) completed the study, with attrition reaching 20% within the first two weeks [11]. It was clear that longitudinal designs erode engagement: the longer patients were asked to submit data, the less likely they were to do so. Even under an escalating compensation model, participants generally engaged at the minimum allowed level despite the opportunity to earn higher compensation, suggesting that financial incentives alone were insufficient to sustain engagement [4]. For us, sustained engagement became not just a research goal but a clinical imperative.

To address this, we turned to study participants, using their feedback to guide the development of the app and engagement interventions intended to support chronic pain management. Implementing the Method for Program Adaptation through Community Engagement (M-PACE) model, uses end-user feedback to iteratively improve a program’s design [11,13]. Originally developed to design a self-management program for older adults, M-PACE assumes that an existing intervention can be improved through iterative modification rather than a de novo design. Given its promise in previous studies, where participant-centered design increased engagement [11][14][15][16], we applied the model to guide our development process.

Our previous report [11] described the initial application of the M-PACE method, in which patient feedback from exit surveys informed the development and testing of Digital Pulse, a feature providing participants with regular summaries of their submitted data that we hypothesized could strengthen engagement. Unfortunately, the feature produced only modest and highly variable engagement gain. Two subsequent M-PACE informed interventions—daily reminders and recipe-based content—also failed to increase app engagement; details are provided in the supplementary material.

Given the limited impact of prior interventions, we adapted our approach to draw feedback from the most engaged patients rather than the broader cohort, as they represented the level of engagement we sought to achieve and were more willing to complete survey responses and participate in phone and email conversations. They reported that the perceived impact of their engagement on chronic pain management motivated their continued use of the app. This informed the development of ‘nudge’ notifications with messages centered on research altruism hoping to establish a link between meaning and engagement [17]. Here, we evaluate the impact of this intervention and, drawing on our experience and literature, evaluate whether research settings are best equipped to achieve and sustain engagement with digital tools.

## Method

### Existing study design and enrollment

This current report is part of a larger, National Institutes of Health-funded study (K0127988) seeking to define the feasibility of deploying digital tools to remotely monitor function in older patients with chronic musculoskeletal pain [4]. The full study design has been described in previous reports; however, we briefly review it here for the reader’s convenience.

During their initial Mass General Brigham outpatient clinic appointment, a physician participating in the Pain Intervention and Digital Research Program (Pain-IDR) evaluated a patient’s eligibility based on the criteria outlined in Table 1. The criteria was intended to avoid bias in screening.

**Table 1.** Study eligibility criteria.

| Criterion | Eligibility requirement |
|---|---|
| Age | 18–120 years old |
| Device access | Owns a smartphone |
| Language | Fluent in English |
| Internet access | Access to Wi-Fi internet and a valid email address |
| Pain Condition | Diagnosis of a chronic musculoskeletal pain condition |
| Substance use (exclusion) | No active substance use disorder per patient report or patient’s medical records |

After eligibility was confirmed, patients met with research staff to learn about the study and, if interested, were enrolled onto the digital app.

### Digital Platform Development

Our research program initially used Beiwe, a digital research platform and mobile app that supported the collection of active and passive data. Active data were self-reported through participant interaction with the platform, whereas passive data were collected without requiring user input. Upon enrollment, participants were instructed to complete two daily “micro surveys”: a modified five-question PROMIS-29 survey (pain survey) and an audio journal. Passive data included GPS location, accelerometer measurements, and smartphone usage statistics [4].

User feedback during the development of Digital Pulse suggested that participants wanted access to their data and engagement features unavailable on the Beiwe platform. Beiwe had several limitations: audio-only data collection, smartphone-based passive sensing without wearable devices, and no participant-facing access to collected data [18].

To address this, Pain-IDR transitioned to the MyDataHelps application which integrated passive and active data collection through wearables, custom scales and surveys. Passive data was collected through personal Apple watches or study-provided Fitbits, including heart rate, sleep, and physical activity. With greater design flexibility, participants were assigned two daily tasks—a Daily Pain survey and Symptom Log—and one weekly task, the PROMIS-10 survey. The Daily Pain survey used a 10-point pain scale (0 = “No Pain” and 10 = “Worst Pain Imaginable”) with an anatomical diagram that allowed patients to identify the location of their pain. The Symptom Log provided patients with a customizable list of symptoms and treatments to select and record by calendar date, as well as a diary prompt to document important features of their pain. Supplementary Figures S1 and S2 illustrate these app features.

### Engagement Intervention

Persistent low engagement prompted a shift from prior extrinsic, utility-based interventions (monetary compensation, Digital Pulse, reminders, and anti-inflammatory recipes) toward one grounded in “altruism for science,” an individual’s desire to contribute to medical research and the advancement of pain management. We configured the MyDataHelps app to deliver ‘nudge’ notifications over 30 days, with messages sent out on Days 3, 7, 11, 14, 18, 21, 25, and 30. Each notification was tailored to the participant’s engagement segment (high or low) on the day it was sent.

For those already enrolled in Pain-IDR at the start of the intervention, Day 0 was anchored to July 23, on which participants received a notification informing them to keep an eye out for upcoming messages from the research team. This was meant to prime their attention back to the app. For participants enrolled after the start of the intervention, Day 0 was anchored on their enrollment date. Given that these participants were enrolled in person by a research assistant, there was no need for an additional notification on Day 0.

A participant was considered to have engaged with the digital app on a given day if records showed they had an entry for either a Daily Pain or PROMIS-10 survey or an update to their Symptom Log. Both records came from MyDataHelps administrative REST API, with survey submissions retrieved from ‘surveyResults’ endpoint, and symptom log entries from the ‘devicedatapoints’ endpoint (type ‘DailyLogEntry’).

Daily engagement was measured as the proportion of expected days on which participants submitted at least one entry of any kind within a rolling 14-day window. The percentage was calculated beginning at enrollment, using a rolling denominator that reflected the number of days since enrollment for the first 13 days and was capped at 14 thereafter. Engagement on the day of enrollment was 100% (1/1), as the Intake Form completed during Pain-IDR onboarding counted as an entry. An individual with 3 entries across unique calendar days in a 14-day window would have an engagement of 21% (3/14), whereas as a participant that has been enrolled for five days with the same 3 entries would have an engagement of 60% (3/5). Participants with engagement ≥50% were classified as “high engagement” and those below 50% as “low engagement.” An automated script ran daily at 8:30 AM to calculate engagement scores and update participant classifications. At 9:00 AM on designated days (Days 3, 7, 11, 14, 18, 21, 25, and 30), participants received a “nudge” notification tailored to their engagement classification. Supplementary Figure S3 shows the notification content for each segment throughout the intervention.

### Data Representation

Figure 1 plots individual engagement scores from Day 0 to Day 30, showing changes following the eight “nudge” notifications. Day-to-day changes of 7% or greater are color-coded: green indicates an increase and red a decrease. Because many participants shared engagement trajectories, segment width reflected the number of individuals following each path. Participants with 0% engagement appeared as a gray band below the x-axis, with band depth corresponding to the number each day. Line segments from Days 0–2 are excluded from highlighted day-to-day changes for different reasons: among participants enrolled after the intervention began, early declines (e.g., 100% to 50% to 33%) reflected the expanding denominator; among those enrolled before the intervention, Days 0–2 preceded the first notification and therefore did not reflect notification response.

**Figure 1.**
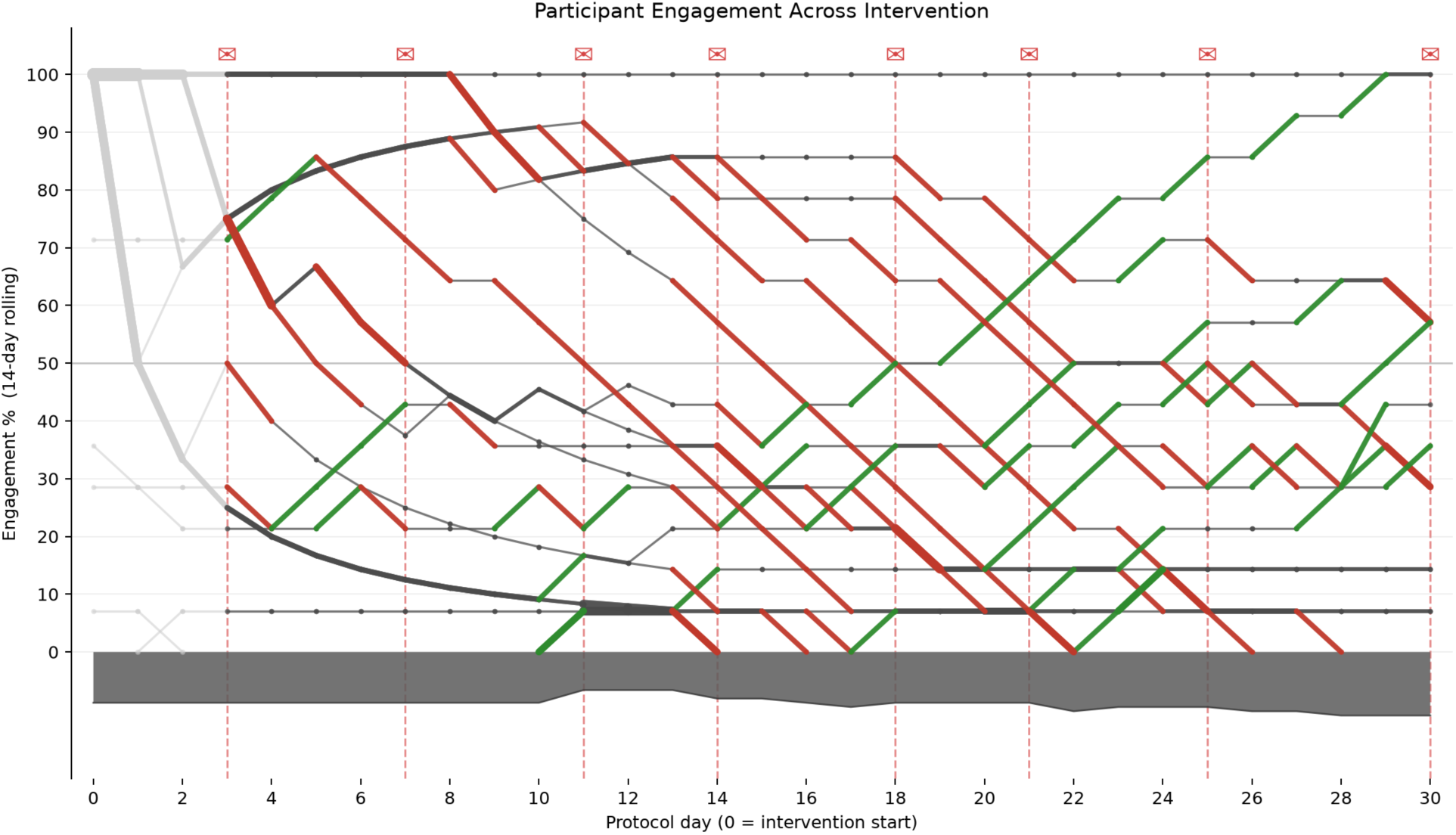
Aggregate engagement trajectories (%) showed no consistent change following the 8-message “nudge”. The line traces each participant’s daily engagement score (%)—the percentage of expected days a participant submitted on, over a rolling 14-day window—across the 30-day intervention. Line thickness is proportional to the number of participants following that trajectory (n=29): 16 baseline participants already in the study as of July 2026 and 13 new participants added during August–September 2026. Line segments are color-coded to show a change in daily engagement score of ≥7 percentage points (green for an increase, red for a decrease). Messages were delivered on days 3, 7, 11, 14 18, 21, 25, and 30, denoted by red dotted vertical lines (). The grey band below the axis shows the daily count of participants at 0% engagement, and days 0–3, preceding the first message, are shown in grey to represent a baseline maturation period. Engagement score is calculated as follows: the numerator is the number of unique calendar days with at least one platform submission; the denominator is the number of expected days—14 for participants enrolled longer than 14 days, or their days enrolled if fewer.

Figure 2 displays the same engagement scores as individual panels per participant. Changes in engagement of 7% or greater are marked by colored triangles (▴ green for increases, ▾ red for decreases). Each panel shows Days 3–33, from the first notification through three days after the final notification, with shaded bands indicating notification days.

**Figure 2.**
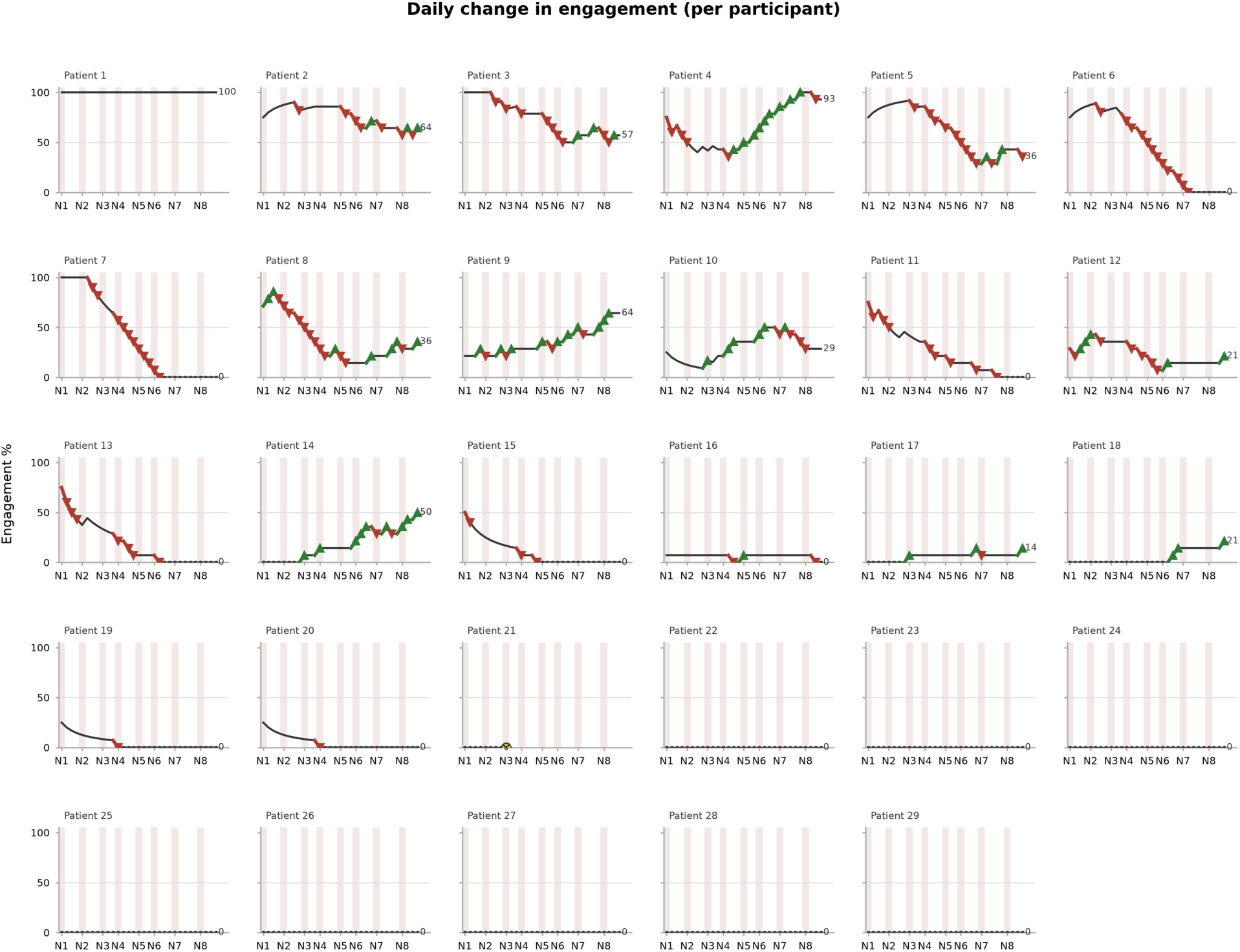
Individual engagement trajectories (%) with digital platform for all 29 participants over the “nudge” message intervention, ordered by mean engagement (highest, top-left). The panels reveal heterogeneity in user activity: sustained engagers, progressive disengagers, and persistent non-engagers. Each panel spans the first message (day 3, N1) through three days past the final message (day 33) to capture any trailing activity; the pre-message baseline (days 0–2) is excluded to isolate the response to the intervention. Messages (N1–N8) are marked by shaded red bands at their protocol-day positions. Colored triangles denote daily engagement score changes of ≥7 points ( ▴ increase, ▾ decrease). Zero-engagement days are marked as dotted line segments along the x-axis, and study withdrawal is denoted by ⓧ. Eight participants showed no engagement throughout the intervention, and one participant withdrew before it ended.

Because engagement scores were calculated over the preceding 14 days, a single score could reflect responses to multiple notifications. To examine engagement around each notification, Figure 3 shows the percentage of participants with at least one recorded entry from two days before (−2, −1) through three days after (+1, +2, +3).

**Figure 3.**
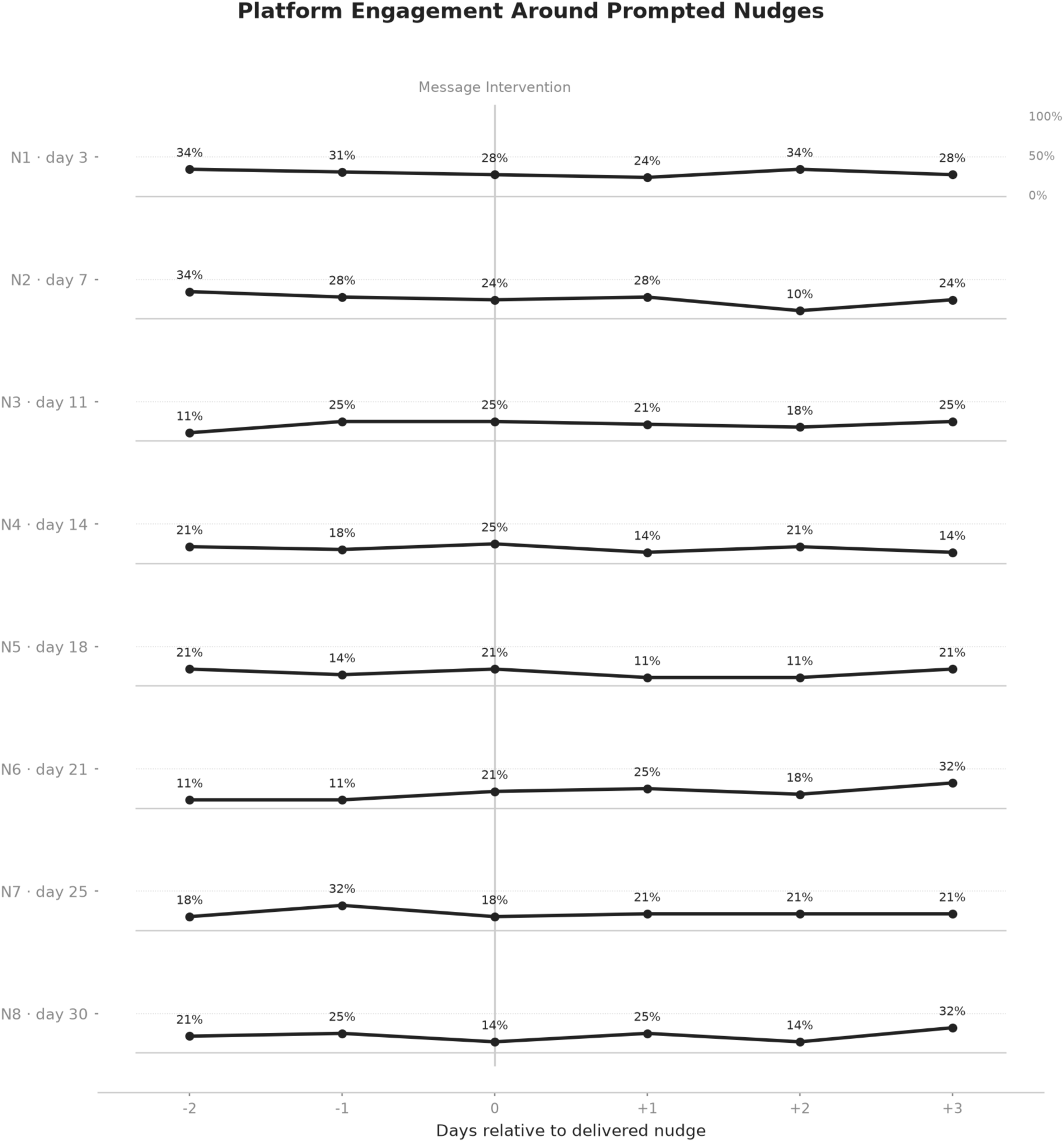
Group-level engagement shows no relationship to “nudge.” Engagement is defined as at least one unique daily submission shown on days surrounding the prompt message. Each line is centered on a message intervention day (day 0), with data spanning two days before delivery (days −2 and −1) and three days after delivery (days +1, +2, and +3). Data points represent the percentage of enrolled participants who were active on the platform each day, defined as completing at least one survey or updating their symptom log.

Figure 4 uses activity data extracted through the MyDataHelps Export Explorer query tool to characterize platform engagement in response to the “nudge” notifications. Google Apps Script was then used to generate any activity dashboard. On the dashboard, an expected entry marked “completed” on its due date was shown with a green box. Daily Pain surveys were due daily, while PROMIS-10 surveys were due weekly. Symptom Log entries were assigned to the date of the log, with any day containing at least one update shown with a green box. Visits to different tabs within the app (Stats, Health, and Exercise) were identified from page-view events. Duration was estimated as the time between a tab’s timestamp and the participant’s next view of one of the other two tabs. If no subsequent tab view occurred, the visit was recorded as having no measurable duration.

**Figure 4.**
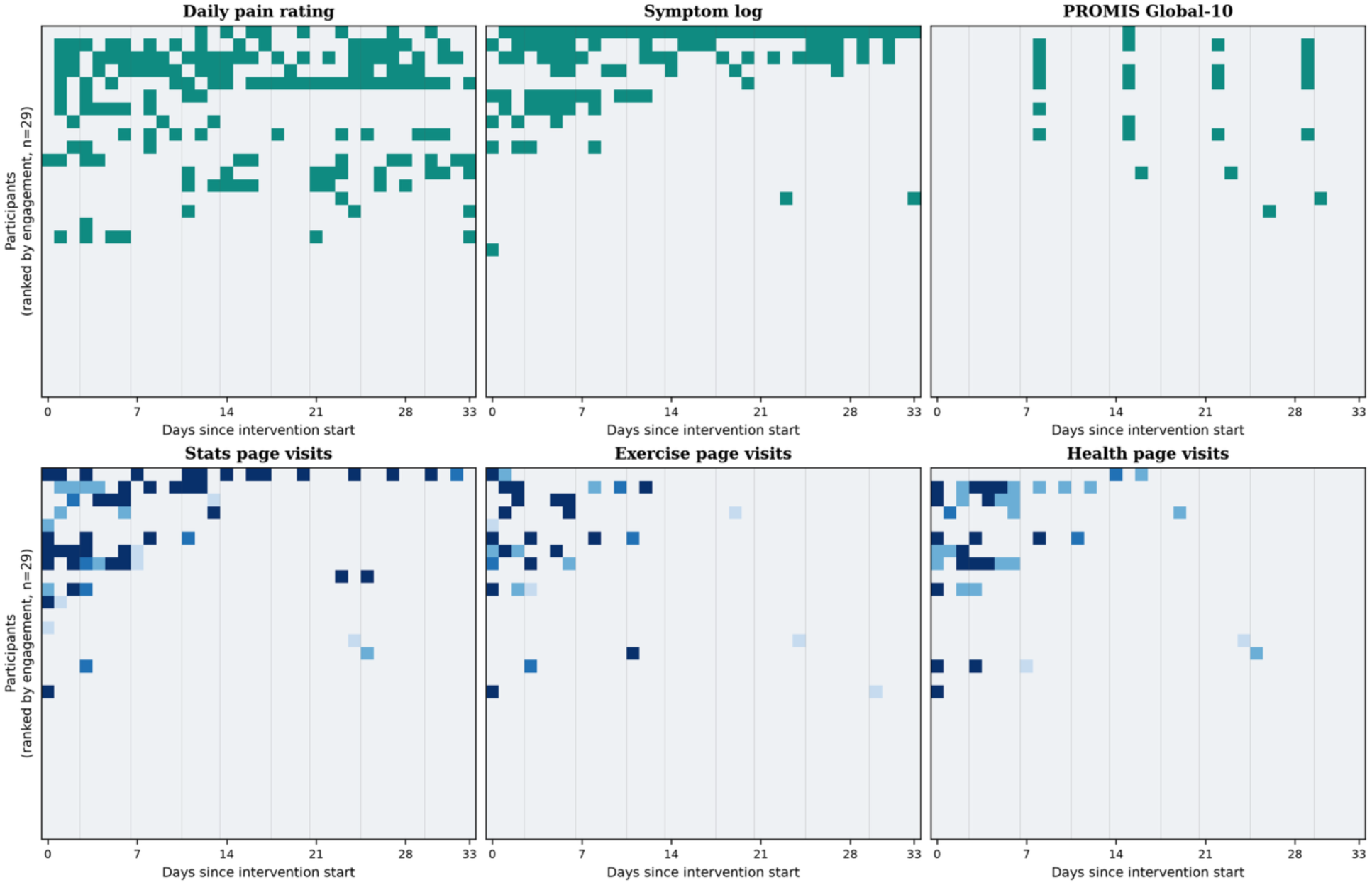
Individuals’ platform interactions showed no clear relationship to “nudge.” Participants were considered engaged on a given day if any submission was registered on the platform — either a survey completion (Pain surveys assigned daily, PROMIS-10 assigned biweekly) or an updated symptom log (prompted daily). In the upper three panels, a teal square marks a protocol day on which the participant submitted the designated survey. In the lower three panels, shaded squares mark time participants spent visiting tabs outside survey and symptom-log completion — tabs offering additional data and resources to explore (Stats, Health, and Exercise) — with color intensity indicating the longest single session on a given tab that day (darkest = sustained visit ≥ 2 min, lightest = opened with no measurable duration). Participants (n = 29) are ordered from highest to lowest engagement, with empty lower rows representing those who did not engage with the platform at all during the intervention. Faint vertical lines mark the days on which nudges were delivered to participants (protocol days 3, 7, 11, 14, 18, 21, 25, and 30). Panels extend through day 30 to capture any trailing change in activity after the final message.

Research staff and participants who deleted the digital app off their phone before the start of the intervention, and therefore did not receive any of the notifications, were excluded from the above analysis.

Per submission requirements, we used the STROBE reporting guideline [19] to draft this manuscript, and the STROBE reporting checklist [20] when editing, included in the online supplemental material.

## Results

Of the 31 participants enrolled between February and September 2026, 2 were excluded because they deleted the app before the intervention began, preventing notification delivery. The remaining 29 participants were analyzed. One withdrew before completing the full intervention period; their data were included through the day before withdrawal (Day 10).

Aggregated and individual engagement trajectories varied across the intervention, with no consistent changes coinciding with notification days. One participant maintained 100% engagement throughout the analysis period; nine had 0% engagement, including the participant who chose to withdraw from the study. From the first notification (Day 3) through the last (Day 30), 3 participants consistently sustained an engagement score of 50% or greater. 7 participants showed a decline in engagement across the intervention, with initial scores of 50% or greater and scores below 50% on Day 30; one participant showed an increase, beginning below 50% and ending above it. The median engagement score was 25% (IQR 0-75) on Day 3 and 0% on Day 30 (0-30.4). (Figure 1,2)

Across the eight “nudge” notifications, an average of 18.8% of participants engaged two days before, 23.0% one day before, and 22.0% on the day of the notification (Figure 3). On the first, second, and third days following the notification, 21.1%, 18.0%, and 24.0% of participants engaged, respectively, on average. Over the course of the intervention, same-day engagement decreased, with 28% of participants engaging on the day of the first notification compared with 14% on the day of the last. Of the eight notifications, only one, delivered on Day 21, was followed by a sustained increase in activity: 11% of participants engaged on each of the two days before the notification, compared with 18–32% on the following three days. The Daily Pain survey most frequently met the engagement criterion, with 17 participants submitting at least one entry (Figure 4). Symptom Log use fell from nine participants at the beginning of the intervention (Days 0-6) to five participants toward the end (Days 28-30). PROMIS-10, which was assigned weekly rather than daily, had the lowest engagement, with no more than six participants submitting an entry throughout the intervention. No measure showed a consistent increase in activity on or after notification days.

## Discussion

Low engagement and high attrition are perennial problems in digital health studies and limited our ability to track functional status. We applied the M-PACE model to incorporate participant feedback in the development of engagement interventions and tested several strategies, including monetary compensation, personalized data feedback through Digital Pulse, daily reminders, and recipe-based content. When these failed to meaningfully improve platform engagement, we deployed “nudge” notifications rooted in “altruism for science.” However, this strategy did not meaningfully improve app engagement. Here we discuss the limitations of our study in the context of larger industry wide standards for digital product development.

### Strengths and Limitations

A central strength of our study was the application of the M-PACE model to incorporate participant feedback into digital tool development. Where traditional application follows a static workflow, with patient input collected in discrete phases and prototype deployment postponed until planned design changes are incorporated, we applied M-PACE as a continuous, iterative process using real-time feedback to refine engagement strategies [11] [19][20][13,21][22].

Our main limitation is common to many pilot studies, where limited budgets restrict sample size, reduce statistical power and limit generalizability. As a result, the influence of engagement interventions on participant activity should be regarded as preliminary and hypothesis-generating, warranting replication in a larger cohort. The “nudge” intervention itself introduced its own set of limitations. Although the app indicated that notifications had been delivered for all analyzed participants, we could not confirm that they viewed them on their smartphones. Because we couldn’t confirm which notifications were viewed and when, the connection between our intervention and engagement cannot be fully determined. We also observed in one participant that disengagement could simply reflect that someone’s pain resolved before the 6-month study period ended. Because the “nudge” intervention draws on intrinsic motivation, its effectiveness may depend on patients’ ongoing personal connection to managing their pain. As we did not measure how changes in pain influenced motivation to engage, this relationship warrants examination in future work.

### Comparison with other studies

Even when an intervention offers clear benefit, people do not necessarily engage with it. Across medicine, a reported 50%–60% of patients diagnosed with a chronic disease do not take their medications as prescribed, either taking them less frequently than directed or stopping altogether [23][24]. Digital health tools demonstrate a similar pattern. In one observational study of digital health app use, only 2% of participants who downloaded an app sustained their use long enough to benefit from it [25]. Digital health studies commonly suggest that engagement could be improved by adjusting data collection parameters (e.g., toggling between 30-second and 2-minute surveys and minimizing the number of questions asked to reduce user fatigue; [4]) and developing better techniques to extract clinically meaningful observations from background noise [26]. This response proposes that poor engagement reflects instrument failure. Our findings suggest that engagement depends not only on the validity of the digital tool, but also on how well it aligns with its target population.

One challenge in applying M-PACE is ensuring that feedback reflects the broader cohort. Because engagement with digital tools varies with sociodemographic factors and personality traits [27], relying on feedback from engaged participants risks overlooking the preferences and motivations of less-engaged users. A separate systematic review reports that 58 of 171 studies involving co-design of digital health tools leaned toward highly engaged superusers rather than ordinary or reluctant ones [28].

Beyond instrument quality, successful adoption also depends on how effectively a digital health tool is positioned for its intended users. Product development outside academia offers an example of this approach, with companies analyzing target markets to determine how best to position their products. The therapeutic footwear brand OOFOS, for example, entered a competitive market by segmenting consumers into five groups (’Workout Warriors, ’Active Occupations,’ ’Regular Exercisers,’ ‘Active Families,’ and ’Pain Sufferers’) and characterized what motivated each group to purchase their product. This approach allowed OOFOS to focus its development and marketing efforts on distinct consumer groups, called a “market segment” [29]. A similar strategy could inform digital health tool development: segmentation based on clinical, demographic, sociocultural, behavioral, and psychological data could help researchers identify target populations and tailor interventions to their needs. In Pain-IDR our standard inclusion/exclusion criteria defined who could participate but did not distinguish which participant segment might be most receptive, as illustrated by Figure 5. A carefully defined “market segment” might have guided our participant selection and digital tool development, thereby improving engagement. Similar strategies in academic settings may be challenging because of infrastructure gaps, including “siloed data bricks and data interoperability challenges, or lack of data science resources” [30].

**Figure 5.**
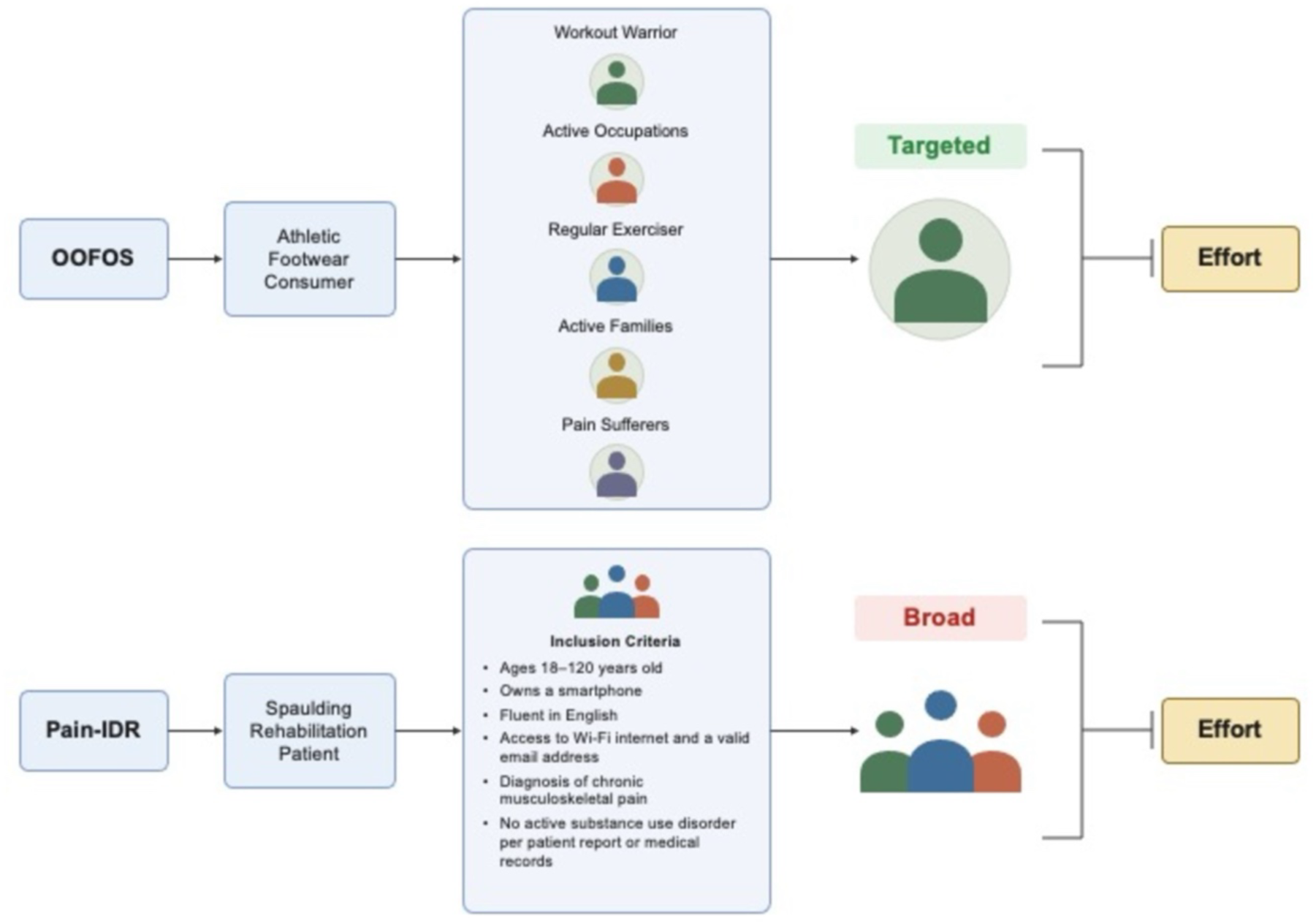
Comparison of industry approach to market segmentation and product development and standard academic study recruitment criteria. OOFOS, an athletic footwear company, carefully evaluated the athletic shoe market, and defined specific market segments (WW, AO, RE, AF, PS). After thorough market research, they chose a single market segment–regular exerciser–to focus product. Pain-IDR defined bespoke engagement solution, then continued to recruit participants based on the more general study inclusion criteria; therefore we tried to sell custom boots to general population.

### Implications for future studies and policymakers

Identifying effective approaches to engagement requires an environment that supports ongoing observation, experimentation, and adaptation. Commercial platforms such as Duolingo illustrate what this process looks like in practice. Over three years, the company conducted more than 2,000 experiments to evaluate user activity and refine its language-learning experience [31]. Even small changes, such as replacing “Continue” with “Commit to My Goal,” were tested to assess their impact on engagement [32]. This iterative process was supported by a large user base — nearly 40 million monthly active users [33]— and substantial financial resources, including $183.3 million in pre-IPO funding [32]. Pain-IDR had a cohort of dozens and operated on a five-year K01 grant of $926,100. To aid the reader in comparing resources available across different digital health and behavioral change platforms, we have researched publicly available information of capital resources available for these studies in Table 2.

**Table 2.** Resourcing and scale of representative commercial digital-health and behaviour-change platforms, compared with the present study. Funding figures from Crunchbase and are approximate. User-base figures are the most recently reported public estimates and use differing definitions (e.g. registered vs monthly active users vs units sold). Team-column ratings are qualitative and illustrative. We note that unless a given company is publicly traded, financial and usage statistics are not audited. The authors cannot guarantee the accuracy of these publicly available numbers; however we provide citations/links for works accessed on 2026-08-11 in Supplemental Material.

| Platform | Total funding raised (USD) | Existing user base | Dedicated engagement/UX/behavioural team |
|---|---|---|---|
| PainIDR K01 (this study) | \$926,100 | ~ 20-40 patients | Minimal — no dedicated UX or behavioural-science staff; engagement handled by a 2–3 person study team (PI and research assistants) |
| Cerebral | \$480M | ~3.1M patients | High — product, data-science and ML teams plus clinical staff |
| Sword Health | \$493.5M | Global member base (enterprise/payer) | High — in-house software/AI and clinical (DPT) product teams |
| Oura | \$1.5B | 5M+ rings sold | High — hardware, firmware, data-science and app/insights teams |
| *Fitbit (Google) | \$66M* | ~33M active users | High — Google-scale engineering, design and data-science |
| Whoop | \$979.8M | ~2.5M members | High — product, data-science and physiology teams |
| Superpower | \$34M | ~10K members | Moderate — lean startup product/engineering team |
| InsideTracker | \$18.2M | 100K+ customers | Moderate — small data-science and product/UX team |
| Noom | \$658.9M | 45–50M sign-ups | High — large product, behavioural-science and engineering org |
| Duolingo | \$183.3M | 116M+ monthly active | High — 800+ FTEs; ~40% engineering; named Retention Team |

\*Fitbit funding is shown pre-2021 Google acquisition; the product is now resourced at Alphabet scale.

Like many digital health tools developed in academic settings, Pain-IDR began as a proof-of-concept study in an environment where limited funding, personnel, and infrastructure can constrain full-scale implementation [34]. Engagement difficulties and attrition further complicate efforts to establish long-term effectiveness [35][36][37][38]. Although commercial platforms illustrate how sustained experimentation can support ongoing refinement, academic studies may lack the resources to maintain this learning process. The challenge, then, is not simply to develop a better engagement intervention, but to establish the conditions needed to identify, test, and refine them for the populations they are intended to serve.

## Conclusion

Digital health initiatives hold great promise to improve patient outcomes and operational efficiency; however, limited user engagement remains a significant barrier. In Pain-IDR, interventions developed through the M-PACE model relied on patient-reported feedback that may not have reflected the broader cohort’s needs and motivations. Consequently, the interventions discussed—Digital Pulse, recipes and anti-inflammatory recipes, and the “nudge” notifications— did not meaningfully improve engagement and support the feasibility of implementing our digital tool for chronic musculoskeletal pain management in the clinical workflow.

These findings suggest that improving engagement requires more than refining a digital tool or developing interventions based on patient feedback alone. Future work may benefit from approaches drawn from technology and product development, including the use of carefully defined “market segments” that draw on behavioral data; targeted adaptation; and iterative testing to identify what works for whom. However, translating these approaches to academic research will require addressing the structural and resource limitations that constrain how these tools are developed and evaluated.

## Data Availability

The data analyzed during the current study is available in the National Archive of Computerized Data on Aging (NACDA) repository.

## Supplemental Material

### 1. Reminders and Anti-inflammatory Recipe Intervention

#### Method

Our approach focused on two hypothesized barriers to engagement: patient forgetfulness and limited perceived platform utility. Daily automated reminders were delivered through MyDataHelps as push notifications over a 10-day period, prompting patients to visit the app and complete their assigned surveys. Separately, a Recipe tab was integrated into the app, providing daily anti-inflammatory and holiday-themed content over a 7-day period. Rather than being made available all at once, recipes were released incrementally, with a new recipe added to the platform each day. To make the recipes more visually appealing and encourage participant interaction, each recipe was formatted with emojis placed next to the ingredients they represented, adding a more engaging and approachable visual element.

Activity was tracked via a dashboard that calculated engagement as the percentage of completed surveys relative to the number of assigned surveys. Dashboard data were extracted using SQL code run within MyDataHelps and compiled into an automated email sent to the principal investigator and clinical research coordinator. The proportion of patients with a submission rate above 50% was measured before and after the engagement interventions were applied to assess their impact.

## Results

Strategies to mitigate hypothesized barriers of patient forgetfulness and limited application utility also yielded negligible engagement changes. Daily reminders rose from 19.1% (n=24,June 30-July 11) to 20.8% (n=26, July 12-22, p=0.47). Anti-inflammatory recipes exhibited a rise in engagement from 20.8% (n=26, June 30-July 11) to 21.7% (n=35,July 12-22, p= 0.69). Thanksgiving recipes, in a similar fashion, increased from 15.9% (n= 38, November 13-21) to 19.5%(n=38, November 22-30; p=0.089). Post-intervention survey data (n=9) indicated 55% of participants had no interest in recipe content, suggesting a disconnect between engagement strategy and participant interest.

### 2. Table 1 works Cited

The datetime and content accessed to produce Table 1 is saved as a series of screen shots or webpage PDFs (printed on date described). We cached these data as they can change over time.

