## Supplementary figures and images for "The Engagement Problem: a question of instrument, cohort, or environment?"

### Supplementary Figure S1

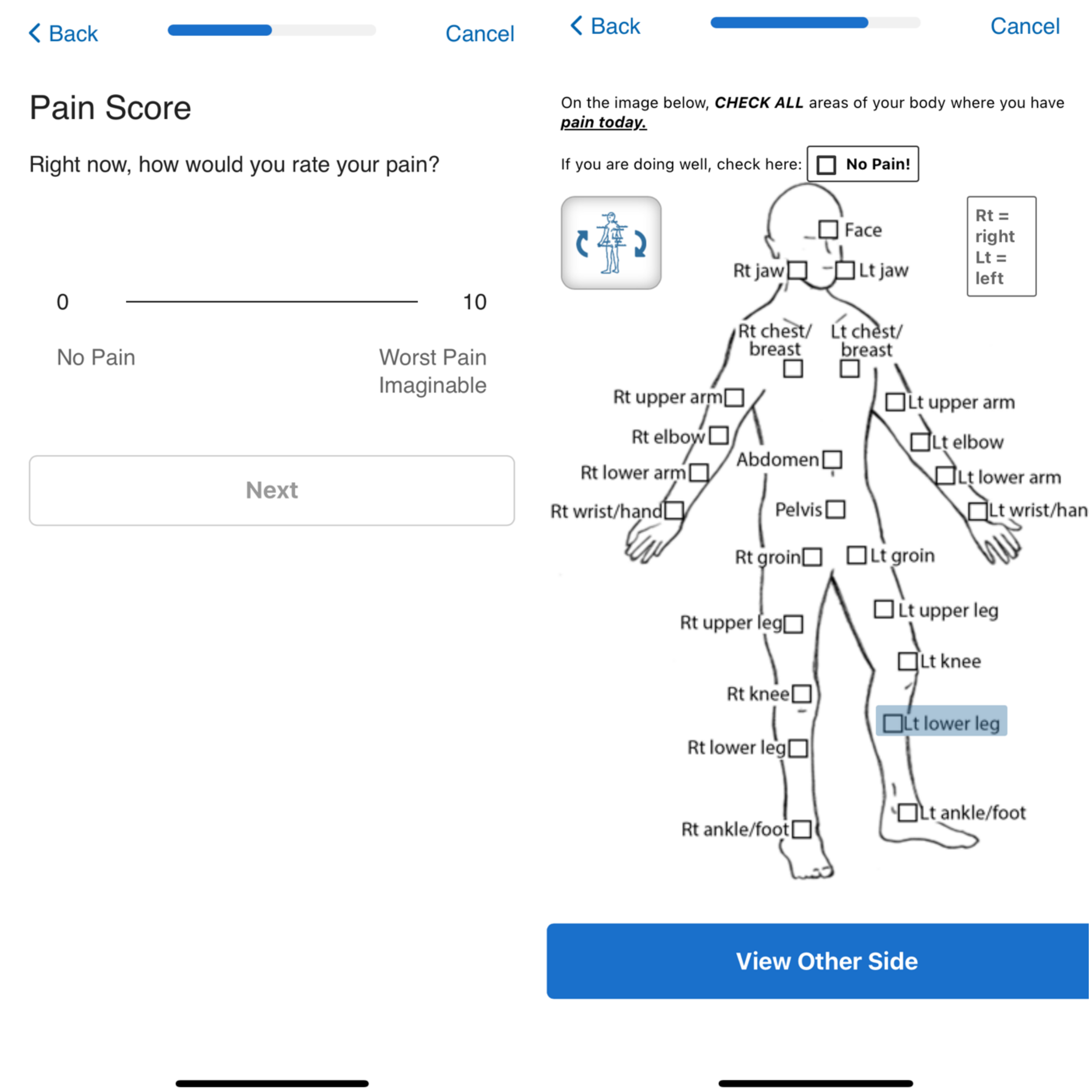


**Figure S1.** Daily Pain Survey interface on the MyDataHelps app.

### Supplementary Figure S2

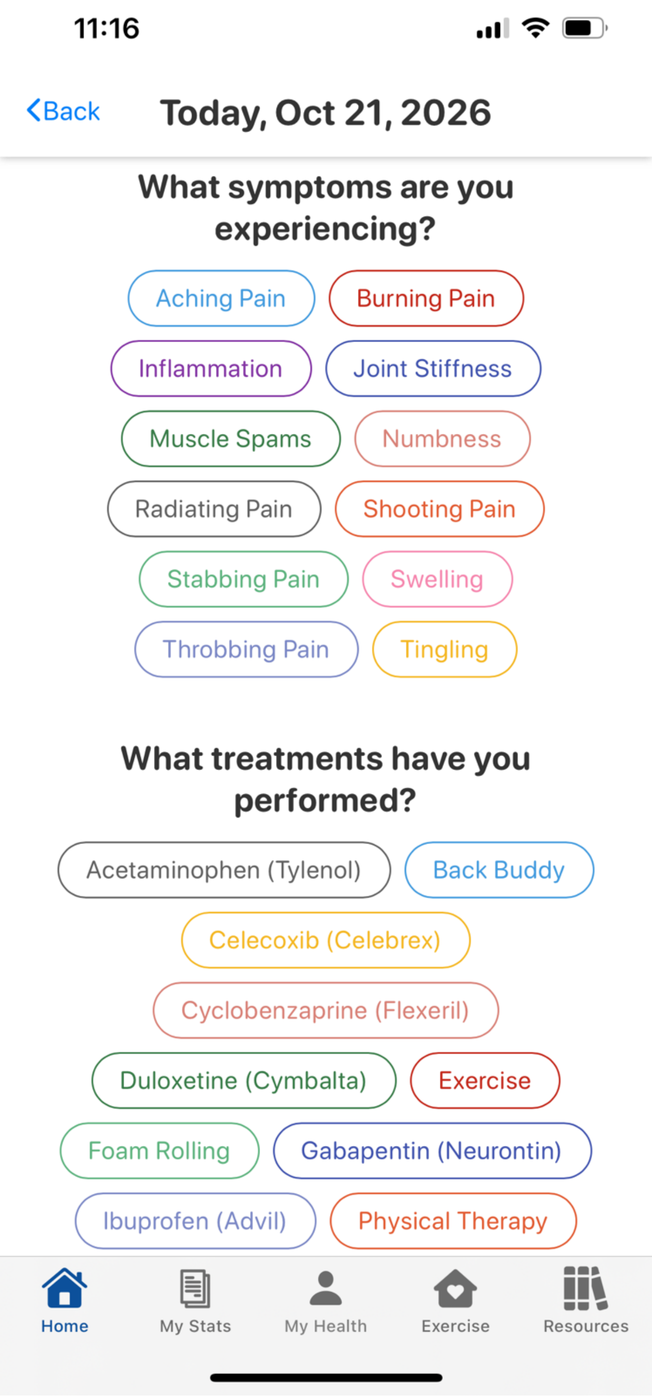



**Figure S2.** Symptom Log interface on the MyDataHelps app.
