## Supplementary Figure S3 for "The Engagement Problem: a question of instrument, cohort, or environment?"

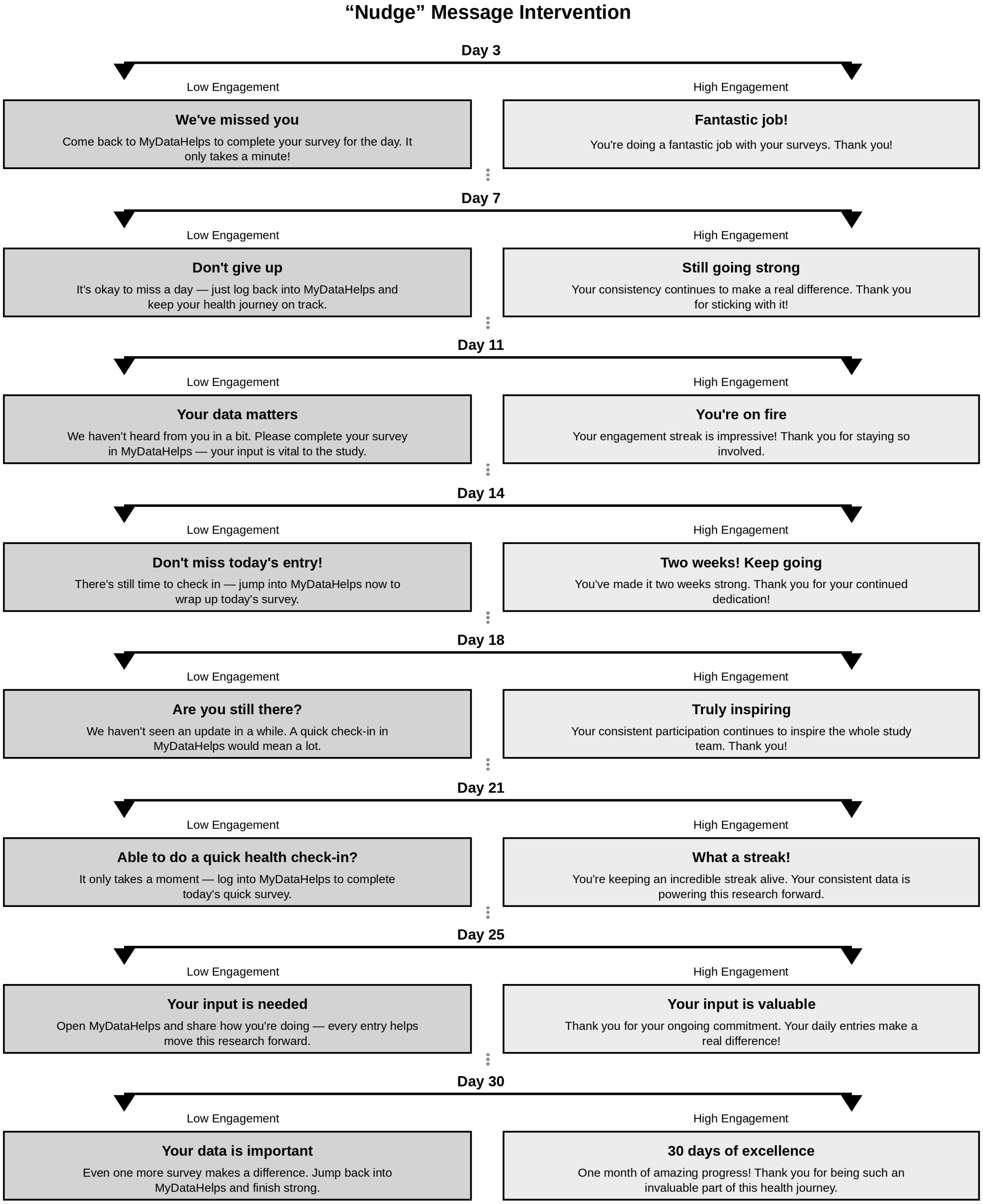



**Figure S3.** “Nudge” notification message content for high- and low-engagement participant segments throughout the intervention.
